# Is Twenty Plenty? Estimated Reduction in Platelet Transfusion Before Lumbar Puncture With a 20×10^3^/μL Threshold

**DOI:** 10.64898/2026.11.27.26368904

**Authors:** Wenyu Pan, Yvonne Lam, Jing Zhang, Marnie Thomas, Marcus Salvador, Rida A Hasan, Maryam Asif, Monica B. Pagano, Yevgen Chornenkyy

## Abstract

**Background:** Platelet transfusion before lumbar puncture (LP) traditionally targets a count of ≥50×10^3^/μL. The 2025 AABB/ICTMG guidelines recommend transfusion when the platelet count is <20×10^3^/μL. We estimated the potential reduction in platelet exposure associated with lower pre-LP transfusion thresholds and assessed documented LP-related bleeding complications and transfusion reactions.

**Study Design/Methods:** We performed a retrospective review of adult LP procedures at two hospitals (2020-2025). Avoidable transfusion procedures and platelet units were modeled at thresholds of <20, <30, and <40×10³/μL, compared with current practice using <50×10³/μL.

**Results/Findings:** Among 10,611 LPs, 8,793 had a documented pre-LP platelet count. Platelets were transfused before 603 procedures, totaling 1,066 units. Of the 526 LPs with platelet counts <50×10^3^/μL, 486 (92.4%) received a total of 917 units, representing 86.0% of all units transfused. These LPs received a mean of 1.9 units (range, 1-6). Most transfusions occurred in inpatient hematology/oncology/transplant settings. After transfusion, 363 of 486 procedures (74.7%) achieved >50×10^3^/μL. No spinal hematomas were identified in the entire cohort. Eighteen transfusion reactions were reported (18/603; 3%), including 2 cases of transfusion-associated circulatory overload.

A modeled transfusion threshold of <20×10³/μL, identified 352 potentially avoidable transfused LP procedures (72.4%) and 592 of 917 platelet units, representing 64.5% of units administered among LPs with platelet count of <50×10³/μL and 55.5% of all (1,066) pre-LP platelet units. Twelve transfusion reactions would have been avoided at threshold <20x10^3^/μL.

**Conclusion:** Lowering the pre-LP platelet transfusion threshold to <20 × 10³/μL could substantially reduce platelet exposure and prevent transfusion reactions.

## Introduction

The 2015 AABB guidelines recommended a preprocedural platelet transfusion threshold of 50 × 10³/μL for lumbar puncture (LP), despite limited supporting evidence^1^. However, that practice has rested more on expert consensus than on direct high-quality evidence specific to LP, and several retrospective studies have questioned whether transfusion to 50 × 10^3^/μL is necessary to prevent clinically important bleeding ^2–4^. In pediatric series, large numbers of LPs have been performed at platelet counts below conventional thresholds without spinal hematoma or other major hemorrhagic complications, while adult data, although more limited, likewise suggest that clinically significant post-LP bleeding is very rare ^2,3,5,6^. Reflecting this evolving evidence base, the 2025 AABB/ICTMG platelet transfusion guideline changed the recommended pre-LP platelet threshold from the prior AABB recommendation of <50 × 10^3^/μL to <20 × 10^3^/μL, citing the extremely low estimated event rate for spinal hematoma and the practical benefit of minimizing unnecessary platelet transfusion and their associated side effects ^7^.

Platelet transfusions are not without risks, and expose patients to adverse events, including allergic and febrile reactions, bacterial contamination with septic transfusion reactions, and serious cardiopulmonary complications that are frequently underrecognized by passive surveillance ^8–10^. More broadly, randomized trials in hematologic malignancy and stem cell transplantation have shown that lower prophylactic platelet thresholds can reduce platelet utilization without clear evidence of worse bleeding in selected settings, supporting continued reappraisal of transfusion triggers that were historically set higher by convention ^11–13^.

Despite growing doubt about the 50 × 10^3^/μL threshold and new guidance favoring 20 × 10^3^/μL for LP, the real-world effect of adopting a lower pre-LP platelet threshold on platelet utilization in adult practice remains poorly quantified. We therefore performed a retrospective cohort study of adult lumbar puncture procedures at several University of Washington hospitals from January 2020 through January 2025 to estimate the number of transfused lumbar punctures, platelet transfusions, and adverse events that could have been avoided if a pre-LP platelet threshold of <20 × 10^3^/μL was used instead of <50 × 10^3^/μL.

## Methods

### Study design and setting

We performed a retrospective cohort study of adult lumbar puncture (LP) procedures at a large academic center with two hospitals, Hospital 1 and Hospital 2 (Hospital 1 included an in/outpatient cancer center) from January 2020 to January 2025 (**Figure 1**, **Supplementary Figure 1, Supplementary Methods**). Ethics committee/Institutional Review Board of University of Washington Medical Center gave ethical approval for this work (IRB# STUDY00024844). The primary aim was to estimate the number of LP needing a platelet transfusion and transfused platelet units that could have been avoided if a pre-LP platelet transfusion threshold of <20 × 10^3^/μL was used instead of <50 × 10^3^/μL. Secondary aims included the reduction in transfusion reactions and complications associated to LP performed with counts < 50 × 10^3^/μL. During the study period, a formal institutional transfusion policy recommended a preprocedural platelet threshold of 50 × 10³/μL for LP but did not specify the number of platelet units to administer. Platelet transfusions were ordered by the treating clinical provider and administered by nursing staff, with the number of units determined by the clinical team.

**Figure 1.**
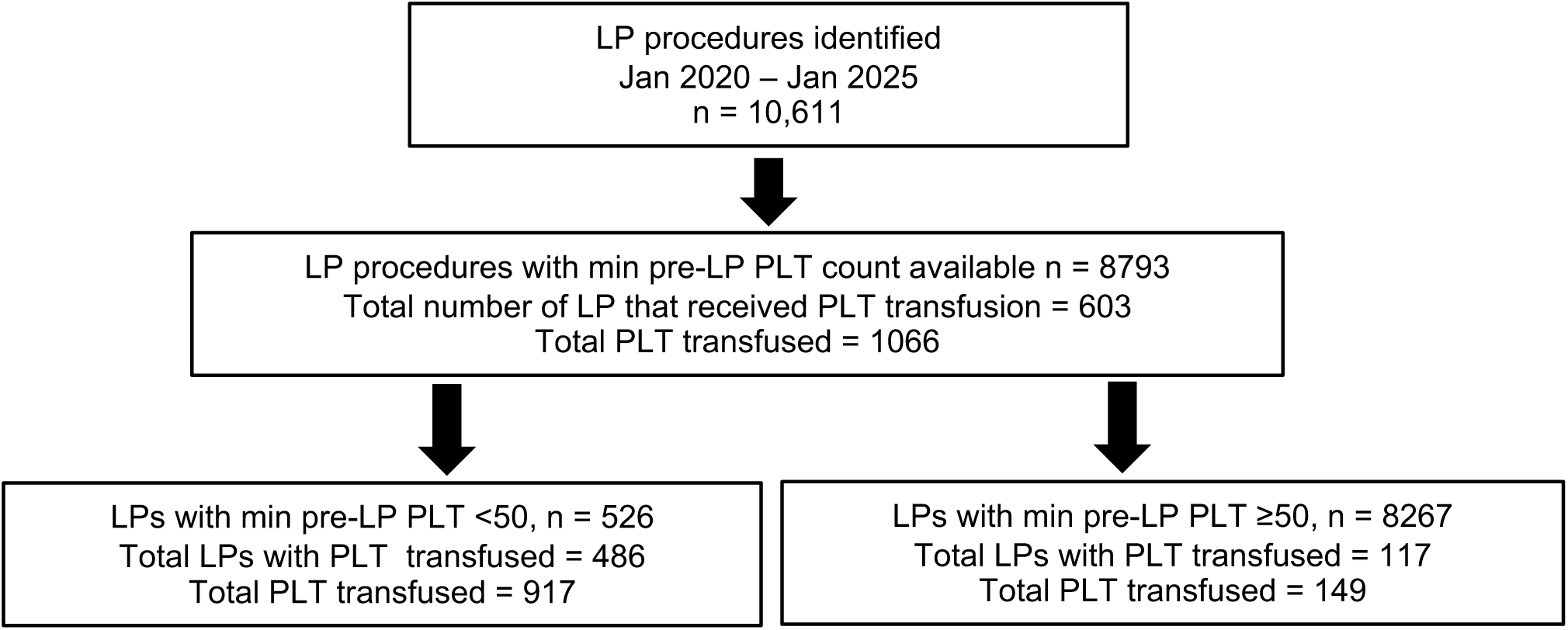
Study design and extracted data for lumbar puncture (LP) procedures performed during study period. Flow diagram demonstrating extracted results from electronic medical health care records with a total of 10,611 LP procedures identified. 1,818 procedures had missing minimum pre-LP PLT values and were excluded. The min pre-LP PLT count was available for 8,793 procedures. Of those, the subset with min PLT <50 ×10⁹/L included 526 procedures, with 486 PLT units transfused. PLT, platelet.

### Data sources and cohort assembly

LP procedures were identified from the electronic health record (EMR) and associated laboratory and transfusion databases. The data source was the Department of Laboratory Medicine and Pathology Postgres data warehouse, which contained extracts from EMR (patient information) and Laboratory Information System. The query searched for cerebrospinal fluid cell count orders from Jan 2020 to Jan 2025, not canceled or credited and not from outside UW or for research purposes.

The unit of analysis was the individual LP procedure rather than the individual patient, because some patients underwent more than one LP during the study period. LP procedures were collected from the EMR using the cerebrospinal fluid count test. Therefore, only LP procedures associated with a cerebrospinal fluid (CSF) cell count order were included. LPs performed solely for intrathecal chemotherapy without an associated CSF cell count order were not captured. For each LP episode, we extracted patient age, sex, care location at the time of LP, ordering facility, pre-procedure platelet counts, platelet transfusions administered before the procedure, transfusion reactions, and LP complications. When available, for each LP procedure we extracted both the minimum platelet count within 24 hours before the CSF collection and the platelet count closest to the CSF collection. The minimum count was used for threshold classification, whereas the closest count served as our best available estimate of the post-transfusion platelet count for assessing transfusion response. No standardized post-transfusion sampling interval was required. When more than one platelet count was available before an LP, the minimum platelet count in the prespecified pre-procedure window was used as the pre-LP platelet value for analysis. Platelet transfusions administered within 24 hours before LP were attributed to that LP episode. Procedures without an available pre-LP platelet count were excluded from the primary analysis.

Because the study objective was to evaluate platelet utilization associated with pre-LP transfusion practice, analyses were performed at the procedure level and stratified by pre-LP platelet count, including <20, 20-29, 30-39, 40-49, and ≥50 × 10^3^/μL.

### Eligibility criteria

All adult LPs performed during the study period with an available pre-LP platelet count were included. We excluded LPs in patients younger than 18 years, cancelled/credited orders, outside UW/research-only orders, and LPs missing the minimum pre-LP platelet count required for threshold classification.

### Definitions

The pre-LP platelet count was defined as the lowest platelet count measured within 24 hours before the LP. These transfusions were identified by timing, regardless of clinical indication. A pre-LP platelet transfusion was defined as any platelet unit transfused within 24 hours before the procedure. Transfusion response was defined as achieving a post-transfusion platelet count >50 × 10³/μL before LP. A transfused LP procedure was an LP in which with at least one platelet unit administered. All platelet units transfused at our institution were apheresis-derived, containing approximately 3×10¹¹ platelets per unit, with an average volume of approximately 300 mL; buffy coat–derived platelets were not used. Between 2020-2025, our platelet inventory included a variable mix of apheresis platelets stored in plasma (∼20–40%) or platelet additive solution (PAS; ∼20–50%), as well as pathogen-reduced platelets in plasma (∼10–15%) and pathogen-reduced platelets in PAS (∼10–15%).

For the primary counterfactual analysis, we modeled an alternative pre-LP transfusion policy in which platelet transfusion would be given only when the platelet count was <20 × 10^3^/μL, consistent with the 2025 AABB/ICTMG platelet transfusion guideline recommendation for patients undergoing lumbar puncture ^7^. Under this modeled policy, platelet transfusions for LPs were considered avoidable when they occurred in LP procedures with pre-LP platelet counts between 20 and 49 × 10^3^/μL. Analyses also modeled lower-utilization policies using thresholds of <40 × 10^3^/μL and <30 × 10^3^/μL.

### Outcomes

The primary outcome was the number of transfused LPs and platelet transfusions that would have been avoided under a modeled <20 × 10^3^/μL pre-LP threshold compared with the observed practice pattern anchored to a 50 × 10^3^/μL threshold.

Secondary outcomes included the distribution of LP procedures and platelet transfusions across pre-LP platelet strata, the number of platelet units transfused per episode, and the proportion of transfused procedures in which the post-transfusion platelet count increased to ≥50 × 10^3^/μL when a repeat platelet count was available before the procedure.

Safety outcomes included adverse transfusion events temporally associated with platelet transfusions and post-LP bleeding complications. Post-LP bleeding complications (spinal or epidural hematomas) within 30 days of LP were evaluated using ICD-10 codes as previously described (**supplementary methods**) ^14^. Briefly, the 30-day window was selected based on the Bodilsen et al study evaluating the risk of spinal hematoma after LP. Based on their results, we did not expect to detect any spinal hematomas. Bodilsen et al found that the 30-day rate of spinal hematoma among LP procedures performed at platelet counts <50 × 10^3^/μL was 3/1,896 (0.16%). As such in our cohort (486 LP procedures), zero to 1 event were expected.

### Statistical analysis

Analyses were primarily descriptive. Categorical variables were summarized as counts and percentages, and continuous variables were summarized as median with interquartile range (IQR) or mean with standard deviation, as appropriate. Platelet transfusion utilization was described overall and by pre-LP platelet stratum.

For threshold modeling, avoided transfused LPs were calculated as the number of observed transfused LPs with pre-LP platelet counts above the modeled threshold and below 50 × 10^3^/μL. Avoided platelet units were calculated by summing the platelet units actually transfused in those procedures, assuming that such transfusions would not have occurred under the lower-threshold policy. Percent reduction was reported relative to platelet units transfused among procedures with pre-LP platelet counts <50 × 10^3^/μL and relative to all platelet units transfused in the cohort. Procedures missing key pre-LP platelet values were excluded from analyses requiring threshold classification.

Statistical analyses were performed using GraphPad Prism (GraphPad Software, Boston, MA; version 11.0.0) and Python 3.12 in Google Colab (Google LLC, Mountain View, CA). An artificial intelligence tool (AI) (ChatGPT, OpenAI, San Francisco, CA), was used to help write and troubleshoot Python code for selected preliminary data analyses. All data analysis was performed in the Colab environment and GraphPad prism. The authors reviewed, verified, and are fully responsible for all content. No AI tool was involved in content generation or in decision-making regarding the scientific conclusions.

## Results

### Cohort characteristics and clinical settings: The <50 × 10³/μL cohort consisted mainly of inpatient hematology, oncology, and transplant patients

A total of 10,611 LP procedures were identified during the study period (**Figure 1**). After excluding 1,818 LPs with missing minimum pre-LP platelet counts, a total of 8,793 LPs remained for analysis. Overall, 603 of 8,793 (6.9%) LP received platelet transfusion in the 24 hours before the procedure, accounting for 1,066 platelet units transfused.

**Table 1** shows our cohort characteristics of LP procedures in patients with platelet counts ≥50×10^3^/μL and those with platelet counts <50×10^3^/μL. Within the <50 × 10^3^/μL subgroup, platelet transfusion was concentrated in inpatient hematology, oncology, and bone marrow transplant (BMT) settings (**Table 2**). This group accounted for 357 of 526 procedures (67.9%), 345 of 486 transfused procedures (71.0%), and 660 of 917 platelet units transfused (72.0%). Radiology/procedure suite accounted for 84 LPs, 81 transfused procedures, and 145 platelet units, whereas intensive care unit (ICU)/critical care accounted for 71 procedures, 51 transfused procedures, and 95 platelet units (**Figure 2A-C**). Emergency Room, other inpatient areas, and operating rooms account for a very small proportion of LPs and platelet transfusions (**Figure 2A-C**). These findings indicate that the platelet use associated with LP is driven mainly by inpatient hematology, oncology, and BMT practice.

**Figure 2.**
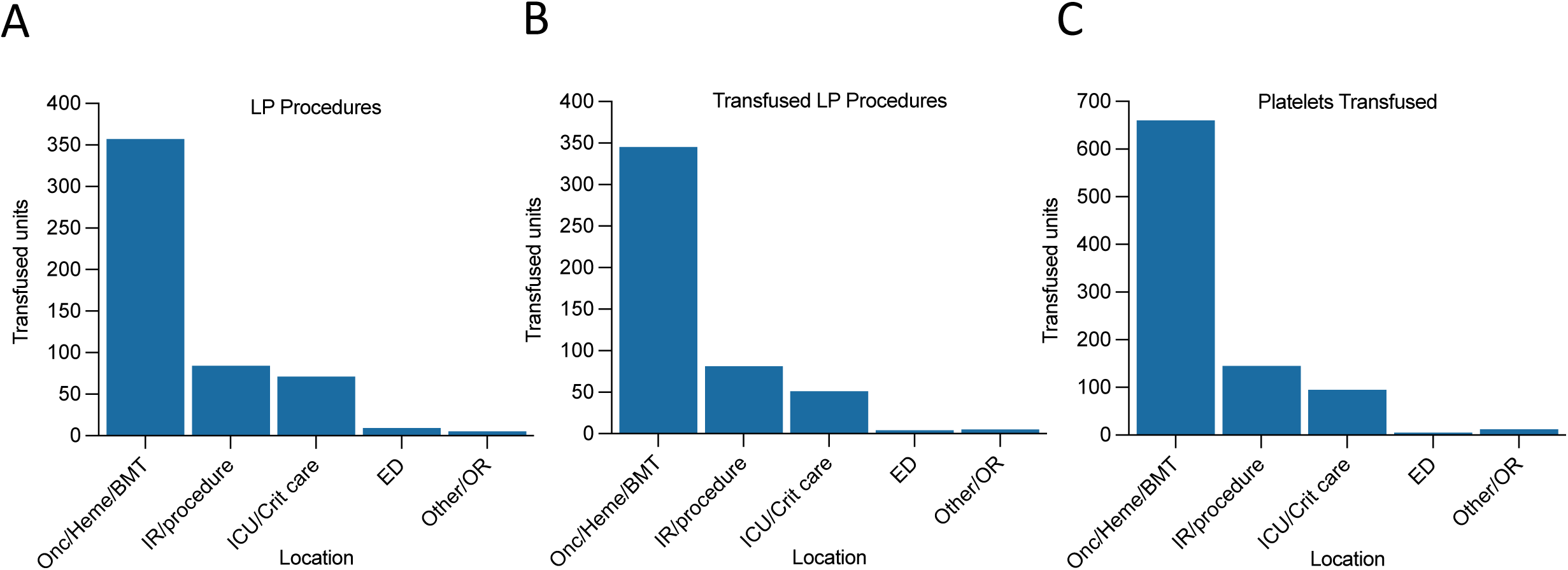
Oncology/Hematology/Transplant accounts for the majority of lumbar puncture procedures requiring platelet transfusion among patients with platelet count <50 ×10⁹/L. **A.** Total lumbar puncture (LP) procedures by hospital location at the time of LP. **B**. Number of LP procedures receiving platelet transfusion within 24 hours prior to LP by location. **C.** Total platelet units transfused within 24 hours prior to LP by location. Bars represent total counts. Oncology/Hematology/Transplant comprised 357/526 (67.9%) of LP procedures, 345/486 (71.0%) transfused LP procedures, and 660/917 (72.0%) of platelet units transfused.

**Table 1.**
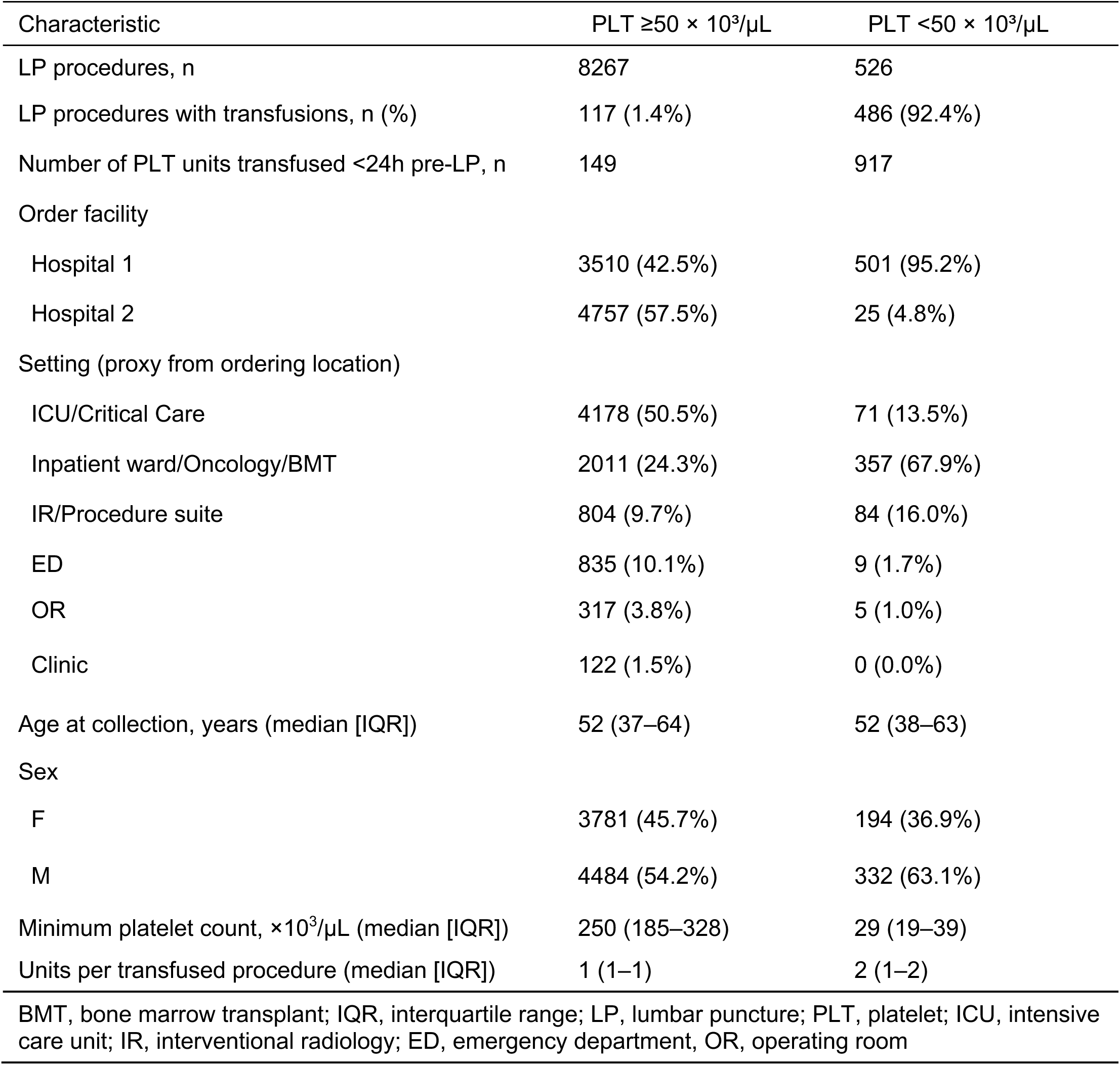
Cohort characteristics of lumbar puncture procedures that received a platelet transfusion within 24 hours prior to lumbar puncture.

| Characteristic | PLT ≥50 × 10<sup>3</sup>/µL | PLT <50 × 10<sup>3</sup>/µL |
|---|---|---|
| LP procedures, n | 8267 | 526 |
| LP procedures with transfusions, n (%) | 117 (1.4%) | 486 (92.4%) |
| Number of PLT units transfused <24h pre-LP, n | 149 | 917 |
| Order facility |  |  |
| Hospital 1 | 3510 (42.5%) | 501 (95.2%) |
| Hospital 2 | 4757 (57.5%) | 25 (4.8%) |
| Setting (proxy from ordering location) |  |  |
| ICU/Critical Care | 4178 (50.5%) | 71 (13.5%) |
| Inpatient ward/Oncology/BMT | 2011 (24.3%) | 357 (67.9%) |
| IR/Procedure suite | 804 (9.7%) | 84 (16.0%) |
| ED | 835 (10.1%) | 9 (1.7%) |
| OR | 317 (3.8%) | 5 (1.0%) |
| Clinic | 122 (1.5%) | 0 (0.0%) |
| Age at collection, years (median [IQR]) | 52 (37–64) | 52 (38–63) |
| Sex |  |  |
| F | 3781 (45.7%) | 194 (36.9%) |
| M | 4484 (54.2%) | 332 (63.1%) |
| Minimum platelet count, ×10<sup>3</sup>/µL (median [IQR]) | 250 (185–328) | 29 (19–39) |
| Units per transfused procedure (median [IQR]) | 1 (1–1) | 2 (1–2) |

BMT, bone marrow transplant; IQR, interquartile range; LP, lumbar puncture; PLT, platelet; ICU, intensive care unit; IR, interventional radiology; ED, emergency department, OR, operating room

**Table 2.**
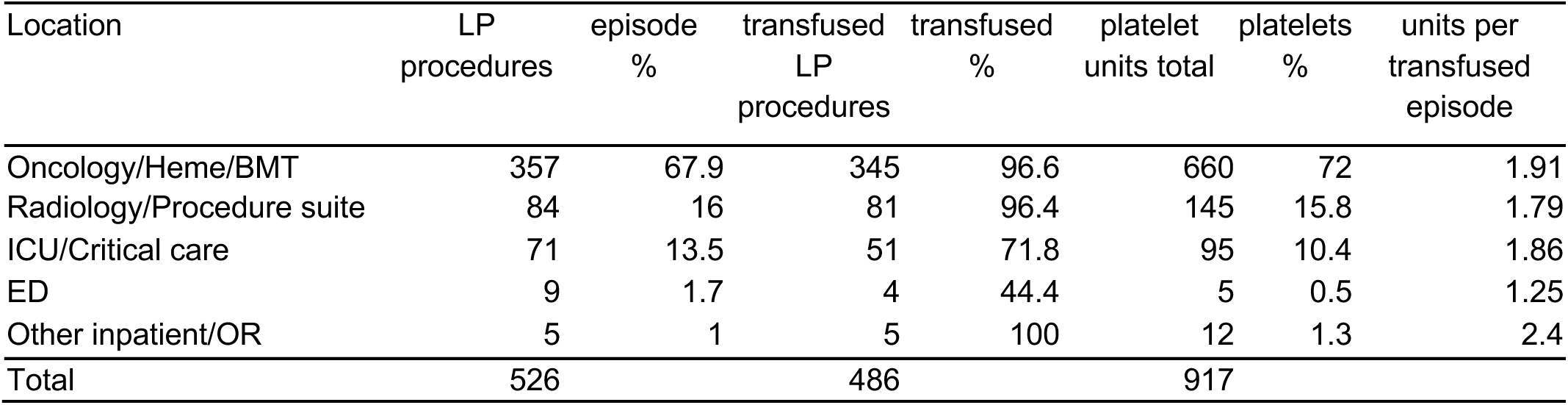
Lumbar puncture procedures and platelet transfusions by location in patients with platelet count <50 × 10³/μL.

| Location | LP procedures | episode % | transfused LP procedures | transfused % | platelet units total | platelets % | units per transfused episode |
|---|---|---|---|---|---|---|---|
| Oncology/Heme/BMT | 357 | 67.9 | 345 | 96.6 | 660 | 72 | 1.91 |
| Radiology/Procedure suite | 84 | 16 | 81 | 96.4 | 145 | 15.8 | 1.79 |
| ICU/Critical care | 71 | 13.5 | 51 | 71.8 | 95 | 10.4 | 1.86 |
| ED | 9 | 1.7 | 4 | 44.4 | 5 | 0.5 | 1.25 |
| Other inpatient/OR | 5 | 1 | 5 | 100 | 12 | 1.3 | 2.4 |
| Total | 526 |  | 486 |  | 917 |  |  |

### Most pre-LP platelet transfusions occur at counts below 50×10^3^/μL, particularly below 30×10^3^/μL. No spinal hematomas were observed in LPs performed below and above 50×10^3^/μL

Among the 8,793 evaluable LPs, 526 (5.9%) had a minimum pre-LP platelet count <50×10^3^/μL; of these, 486 LPs (92.4%) received platelet transfusion(s), accounting for 917 platelet units (86% of all platelet units transfused during this time period). By comparison, among 8,267 procedures with pre-LP platelet counts ≥50×10^3^/μL, 117 (1.4%) LPs received platelet transfusion, accounting for 149 platelet units (14% of units). Thus, most pre-LP platelet use was concentrated in LPs with platelet counts <50×10^3^/μL.

Of the 526 LP procedures with minimum pre-LP platelet count <50×10^3^/μL, 486 procedures (92.4%) received transfusions and 123 transfused procedures (25.3%) still had a count of <50×10^3^/μL (median 44×10^3^/μL and IQR 41–48×10^3^/μL) prior to undergoing a LP. Forty (7.6%) procedures with min pre-LP PLT count of <50×10^3^/μL (median 41×10^3^/μL and IQR 33-49x10^3^/μL) that did not receive transfusions, also underwent a LP. No spinal hematomas were identified among LPs performed at platelet counts below or above 50×10^3^/μL. There were 163 (30.9%) LPs done with a platelet count <50×10^3^/μL, 123 (75.4%) of these were transfused with platelets but did not bump to 50×10^3^/μL or above, and 40 (32.5%) were not transfused at all. There were no spinal hematomas in this group.

Transfused procedures increased as pre-LP platelet counts decreased. As expected, most pre-LP platelet use occurred in patients with the lowest platelet counts, with the 20-29×10^3^/μL and <20×10^3^/μL strata accounting for the largest share of both transfused procedures and total units transfused **(Table 3)**. In these strata, 126 of 132 (95.4%) LPs and 134 of 136 (98.5%) LPs were transfused, accounting for 250 (25%) and 325 (35%) units, respectively. In contrast, the 30-39×10^3^/μL and 40-49×10^3^/μL strata accounted for 197 (21%) and 145 (16%) units, respectively. Units transfused per procedure also increased as platelet counts declined, from 1.3 units in the 40-49×10^3^/μL stratum to 2.4 units in the <20×10^3^/μL stratum. And at lower platelet counts there were more instances where multiple units were transfused prior to LP, underscoring that platelet utilization was concentrated among the most thrombocytopenic patients (**Table 3, Supplementary Figure 2**). Of the 134 transfused LPs with a pretransfusion count was <20 × 10^3^/μL, 21 (15.6%) involved transfusion of a single platelet unit. In 20 of 21 LPs (95.2%), a single unit was sufficient to achieve a posttransfusion platelet count >20 × 10^3^/μL; and in 18 of 21 (85.7%) was sufficient to achieve >50 × 10^3^/μL.

**Table 3.**
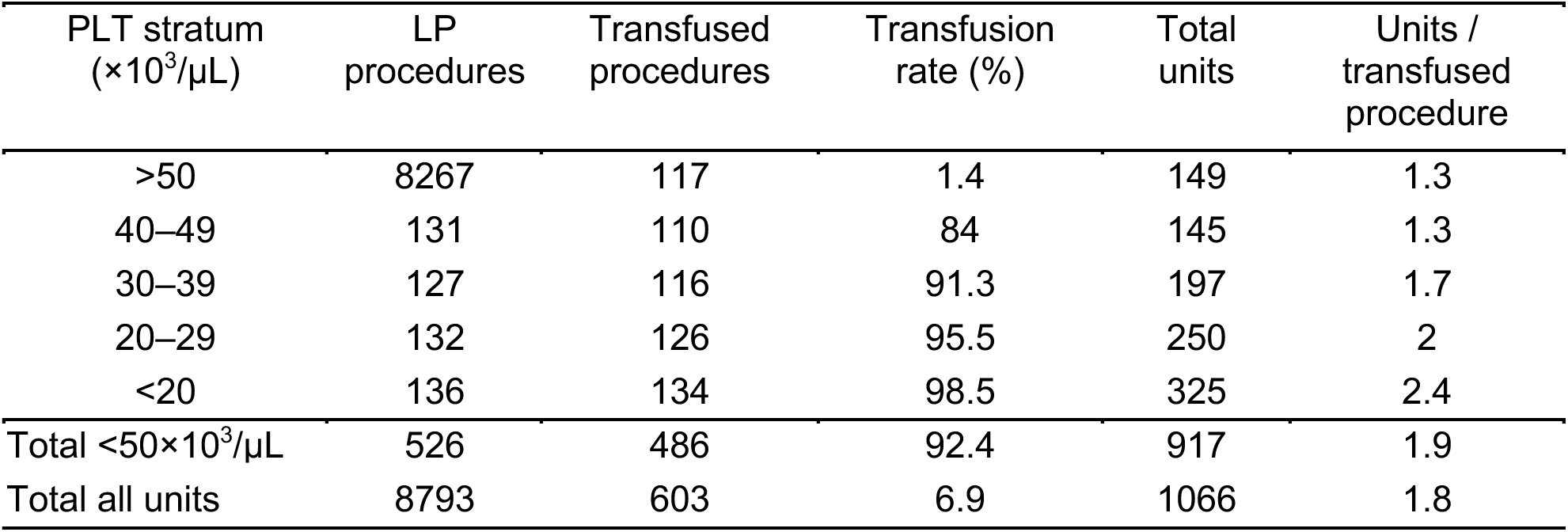
Lumbar puncture procedures and platelets transfused per platelet stratum.

| PLT stratum (×10<sup>3</sup>/µL) | LP procedures | Transfused procedures | Transfusion rate (%) | Total units | Units / transfused procedure |
|---|---|---|---|---|---|
| >50 | 8267 | 117 | 1.4 | 149 | 1.3 |
| 40–49 | 131 | 110 | 84 | 145 | 1.3 |
| 30–39 | 127 | 116 | 91.3 | 197 | 1.7 |
| 20–29 | 132 | 126 | 95.5 | 250 | 2 |
| <20 | 136 | 134 | 98.5 | 325 | 2.4 |
| Total <50×10<sup>3</sup>/µL | 526 | 486 | 92.4 | 917 | 1.9 |
| Total all units | 8793 | 603 | 6.9 | 1066 | 1.8 |

Notably, within the 40-49×10^3^/μL subgroup, nearly half of transfused procedures (51/110, 46.4%) and 40.7% of transfused units (59/145) occurred at platelet counts of 45-49×10^3^/μL, suggesting that transfusions in this range were often driven by the procedural threshold itself rather than by more severe thrombocytopenia (**Supplementary Table 1**).

### Reaching 50x10^3^/μL often requires multiple units and failed in about one-third of patients

Despite frequent preprocedural transfusion, correction to a post-transfusion platelet count >50×10^3^/μL was incomplete. Among 486 transfused LP procedures with pre-LP platelet counts <50×10^3^/μL, 363 procedures (74.7%) achieved a post-transfusion platelet count >50×10^3^/μL, whereas 123 procedures (25.3%) did not (**Supplementary Table 2, 3**). Responders received 634 of 917 total units (69.1%), compared with 283 units (30.9%) in non-responders. Median pretransfusion platelet counts were 29×10^3^/μL (IQR, 19-39) in responders and 25×10^3^/μL (IQR, 15-35) in non-responders. Both groups received a median of 2 platelet units, although the IQR was wider among non-responders (1-3 vs 1-2 units). Median post-transfusion platelet counts were 62×10^3^/μL (IQR, 56-73) in responders and 44 × 10^3^/μL (IQR, 41-48) in non-responders. These data indicate that reaching a target platelet count of 50×10^3^/μL often required multiple units and still failed in approximately one-quarter of transfused procedures and one third of total platelet units transfused (**Supplementary Table 2**).

### Lower transfusion thresholds can avoid platelet use

The new guideline-recommended threshold of <20×10^3^/μL was associated with the largest modeled reduction in platelet use, avoiding 352 transfused procedures and 592 platelet units, equivalent to 64.5% of platelet units transfused among LP procedures with pre-LP platelet counts <50×10^3^/μL and 55.5% of all platelet units transfused in the cohort (**Table 4**, **Figure 3**). Even a more conservative threshold of <30×10^3^/μL would have avoided 342 platelet units, or more than one-third of platelet use in the <50×10^3^/μL group, while a threshold of <40×10^3^/μL would still have reduced utilization by 145 units.

**Figure 3.**
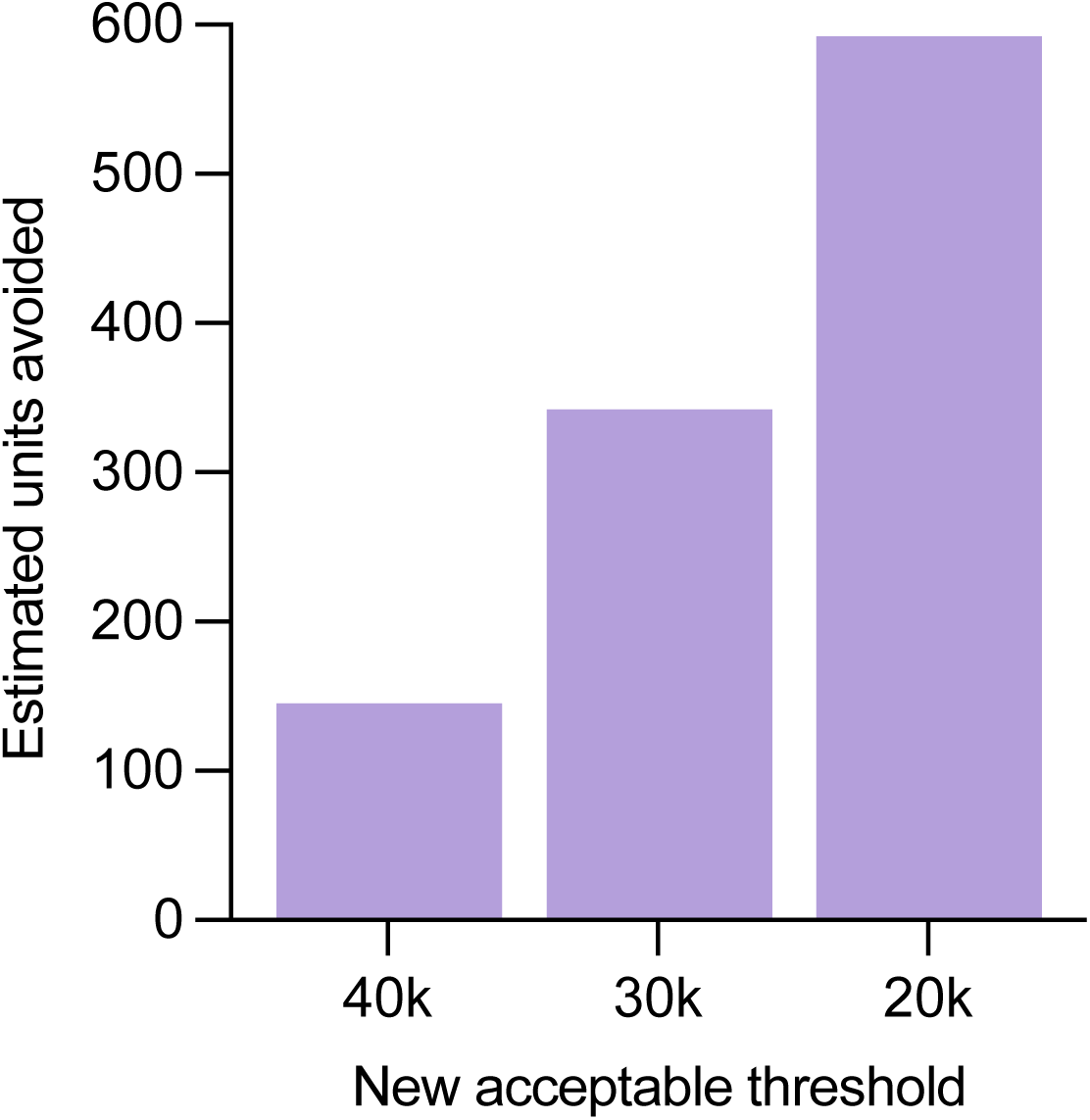
Estimated platelet units avoided by lowering the prophylactic transfusion threshold prior to lumbar puncture. Bar plot shows the modeled number of platelet units that would be avoided if the transfusion threshold were lowered from <50×10³/μL to <40, <30, or <20×10³/μL. “Units avoided” were calculated by summing the platelet units actually transfused in procedures with pre-LP platelet counts between the new threshold and <50×10³/μL, assuming these transfusions would not have been given under the lower-threshold policy.

**Table 4.** Threshold impact on platelet transfusion avoided.

| Policy threshold (transfused if X10<sup>3</sup>/µL) | Transfused procedures avoided vs 50x10<sup>3</sup>/µL policy | Transfused procedures avoided (%) | PLT units avoided vs 50x10<sup>3</sup>/µL | Avoided units as % of units transfused when <50x10<sup>3</sup>/µL (n=917) | Avoided units as % of all units (n=1066) |
|---|---|---|---|---|---|
| <50 | 0 | 0 | 0 | 0 | - |
| <40 | 110 | 12 | 145 | 15.8 | 13.6 |
| <30 | 226 | 31 | 342 | 37.3 | 32 |
| <20 | 352 | 48.2 | 592 | 64.5 | 55.5 |
| Total LP procedures with transfusion | 486 | Total PLT units transfused at | 917 | Total PLT units transfused | 1066 |

### Lower thresholds reduce transfusion-related reactions

A total of 18 reported transfusion reactions were identified among platelet transfusions administered before LP (**Table 5**). These included 2 cases of transfusion-associated circulatory overload (TACO), 7 febrile and 7 allergic reactions, 1 hypotensive reaction, and 1 reaction classified as other. The two TACO cases occurred during administration of the 2^nd^ and 4^th^ platelet units, respectively; both patients were approximately 2L net fluid positive at the time of transfusion. In the first case (TACO #2) the patient had a pre-LP platelet count of 42×10³/μL, the patient received one platelet unit, went up to 47×10³/μL, and after 80mL of second platelet unit developed TACO. The second patient (TACO #1) had a complex oncologic medical history including splenomegaly. Twenty-four hours prior to the LP the patient had a platelet count of 7×10³/μL, platelet goal was raised to 50×10³/μL, with goal to return to 10×10³/μL after the LP. In addition to 1 packed red blood cell unit and after 4 sequential platelet units (platelet stacking) the platelet count was 36×10³/μL. The patient developed TACO, returned to baseline, received a 5^th^ volume reduced platelet with a 27×10³/μL post count, and then underwent fluoroscopic guided LP by interventional radiology. Reaction-associated transfusions occurred across a wide range of pretransfusion platelet counts, including counts well above 20×10^3^/μL, indicating that at least some of these exposures would likely have been avoidable under lower pre-LP transfusion thresholds.

**Table 5.** Transfusion Reactions Related to Platelets Transfused Prior to Lumbar Puncture.

| Patient | Age | Sex | PLT units Transfused | Pre-transfusion count (×10<sup>3</sup>/µL) | Post-transfusion count (×10<sup>3</sup>/µL) | Transfusion Reaction |
|---|---|---|---|---|---|---|
| 1 | 30–39 | F | 5 | 7 | 27 | TACO |
| 2 | 20–29 | M | 2 | 42 | 47 | TACO |
| 3 | 50–59 | F | 3 | 5 | 42 | FNHTR |
| 4 | 50–59 | M | 5 | 23 | 23 | FNHTR |
| 5 | 20–29 | M | 2 | 23 | 44 | FNHTR |
| 6 | 30–39 | F | 4 | 24 | 48 | FNHTR |
| 7 | 40–49 | M | 1 | 28 | 67 | FNHTR |
| 8 | 40–49 | F | 1 | 42 | 59 | FNHTR |
| 9 | 60–69 | M | 3 | 44 | 65 | FNHTR |
| 10 | 60–69 | M | 2 | 13 | 58 | Allergic |
| 11 | 20–29 | M | 3 | 16 | 96 | Allergic |
| 12 | 30–39 | M | 2 | 28 | 49 | Allergic |
| 13 | 80–89 | M | 1 | 31 | 55 | Allergic |
| 14 | 40–49 | F | 2 | 31 | 45 | Allergic |
| 15 | 60–69 | M | 1 | 35 | 51 | Allergic |
| 16 | 60–69 | F | 1 | 53 | 107 | Allergic |
| 17 | 70–79 | F | 2 | 19 | 44 | Hypotensive |
| 18 | 40–49 | F | 2 | 18 | 54 | Other |

Green shading identifies transfusion reactions associated with potentially avoidable platelet transfusions under the modeled <20 × 10^3^/µL threshold. Patient ages are presented in non-overlapping 10-year intervals to preserve patient confidentiality. Platelet units transfused represent the cumulative number administered within 24 hours before LP, rather than the number administered during the individual transfusion associated with the reaction. FNHTR, Febrile non-hemolytic transfusion reaction, TACO, Transfusion Associated Circulatory Overload

## Discussion

In this retrospective cohort of adult LP procedures, preprocedural platelet use was heavily concentrated among patients with platelet counts below 50 × 10^3^/μL, and modeled adoption of lower transfusion thresholds was associated with substantial reductions in platelet utilization. Under the 2025 AABB/ICTMG guideline-recommended threshold of <20 × 10^3^/μL, our cohort would have avoided 352 transfused procedures and 592 platelet units (over a 5 year period, evaluating specifically LPs). These findings suggest that a large proportion of current pre-LP platelet use is potentially avoidable^7^

Platelet transfusion is not a trivial intervention. Platelets are a scarce and operationally vulnerable blood component, with the growing problem of “platelet insecurity,” driven by collection, manufacturing, and demand pressures. In that context, reducing discretionary or weakly evidence-based transfusion helps with broader blood system resilience^15^. Additionally, randomized trials have demonstrated harm with platelet transfusions. The PlaNeT-2/MATISSE trial found that a liberal platelet transfusion threshold in preterm neonates significantly increased the risk of major bleeding, death, and neurodevelopmental impairment at 2 years compared with a restrictive threshold, and the PATCH trial showed that platelet transfusion in patients with antiplatelet-associated intracerebral hemorrhage was associated with worse functional outcomes compared with standard care ^16,17^.

Our results are directionally aligned with the 2025 AABB/ICTMG platelet transfusion guideline, which lowered the recommended platelet threshold before LP from the historic 50 × 10^3^/μL standard to <20 × 10^3^/μL, explicitly citing the very low estimated event rate for spinal hematoma and the practical value of minimizing unnecessary transfusion. A recent simulation analysis by Metcalf et al. estimated a minimal median difference in spinal hematoma risk (0.005 per 1,000 LPs) between restrictive (<20 × 10³/μL) and liberal (<50 × 10³/μL) platelet transfusion strategies, while suggesting that reductions in TACO may outweigh the potential bleeding risk ^18^. At the same time, our study should not be overinterpreted as proving the safety of any specific threshold, because it was designed to model utilization rather than to definitively compare LP-associated bleeding outcomes across transfusion triggers ^7^.

The 2015 AABB guidelines recommended a preprocedural platelet threshold of 50 × 10³/μL for lumbar puncture despite very low-certainty supporting evidence^1^. This recommendation may have reinforced more liberal transfusion practices and increased unnecessary platelet exposure. The updated 2025 AABB/ICTMG guidelines, which recommend transfusion at platelet counts <20 × 10³/μL, reflect accumulating evidence supporting a more restrictive transfusion approach. Our findings support implementation of the updated 20 × 10³/μL threshold and highlight the importance of multidisciplinary collaboration to address barriers to clinical adoption.^7^

One of the most clinically useful findings in our cohort is that the conventional 50 × 10^3^/μL target appears not only liberal, but inefficient. Nearly half of transfused procedures in the 40-49 × 10^3^/μL stratum occurred at platelet counts of 45-49 × 10^3^/μL, suggesting that many of these transfusions were driven primarily by the procedural threshold itself rather than by more severe thrombocytopenia. Moreover, among transfused procedures with pre-LP platelet counts <50 × 10^3^/μL, approximately one-quarter (25.3%) still failed to achieve a post-transfusion platelet count above 50×10^3^/μL despite receiving a median of 2 platelet units. In other words, the practice often consumes multiple units in pursuit of a target that is not consistently reached.

In our study, we did not explore factors distinguishing responders from non-responders, including immune or non-immune causes, platelet unit characteristics, or underlying diagnosis, as these analyses were beyond the scope of the current study. Although PLADO reported poor corrected count (CCI) increments in approximately 17% of platelet transfusions regardless of alloimmunization status^19^ and we reported ∼25% as non-responders, this is not directly comparable to our endpoint, which used a single absolute platelet increment within 24 hours and failure to achieve the pre-lumbar puncture platelet threshold rather than CCI-based refractoriness. The higher apparent non-response rate in our cohort therefore likely reflects differences in endpoint definition and real-world timing of post-transfusion platelet counts.

The broader LP literature supports re-examination of the traditional 50 × 10^3^/μL threshold. Prior retrospective studies have found that serious hemorrhagic complications after LP are rare, that the evidence base supporting a universal 50 × 10^3^/μL cutoff is limited, and that prophylactic platelet transfusion before LP has not been conclusively shown to prevent major bleeding complications ^5,6,14^. Chung and colleagues, for example, noted that bleeding and neurologic complications from LP are rare and that there is no proof that prophylactic platelet transfusion decreases the theoretical risk of spinal hematoma ^3^. More recent observational work has similarly argued that the “floor is not firm” and failed to show a significant increase in post-LP spinal bleeding among thrombocytopenic patients compared with matched controls^4^. In a retrospective study of fluoroscopy-guided LP following implementation of a 20 × 10³/μL platelet threshold, Habib et al. reported no postprocedural complications among 128 adults with hematologic malignancies, including 46 in the lower-platelet-count group, although most of these patients received platelet transfusions ^20^. And, in our entire cohort, no spinal hematomas were identified similar to what has been previously described by Bodilsen et al ^14^.

Our findings are also consistent with the larger platelet transfusion literature outside the LP setting. Randomized trials in acute leukemia and stem cell transplantation have shown that lower prophylactic platelet triggers can reduce platelet use without clear evidence of worse bleeding outcomes in selected populations ^11^. Rebulla et al. reported that lowering the prophylactic trigger from 20,000/μL to 10,000/μL avoided platelet exposure by 21.5% without a significant difference in major bleeding, and Diedrich et al. found that a trigger of <10 × 10^9^/L instead of <30 × 10^9^/L in allogeneic transplant recipients avoided platelet exposure with comparable bleeding outcomes ^13^. These studies do not directly answer the LP question, but they reinforce the broader principle that historically liberal platelet thresholds deserve reassessment rather than automatic preservation^12^.

The adverse reaction data in our cohort provide another reason to avoid unnecessary preprocedural platelet transfusion. Although the absolute number of reactions was small, febrile and allergic reactions predominated, and transfusion-associated circulatory overload was also observed. More broadly, platelet transfusion carries risks that include underrecognized septic transfusion reactions from bacterial contamination and cardiopulmonary complications that are more readily detected by active than passive surveillance ^9,10^. Each avoided platelet unit is not just a resource saved, but more importantly, a patient exposure avoided.

This study has several limitations. It was retrospective and conducted within a single health system (two academic hospitals), which may limit generalizability. Additionally, the relatively frequent administration of multiple platelet units before LP at our institution may reflect local transfusion practices that are not representative of other centers. Both TACO events occurred during administration of multiple platelet units in patients with approximately 2 L net positive fluid balance, which may limit the generalizability of these observations to centers with more restrictive platelet transfusion practices. The unit of analysis was the LP procedure rather than the patient, and procedures with missing pre-LP platelet counts were excluded from threshold-based analyses. Because LP procedures were identified using CSF cell count orders, procedures performed without associated CSF cell count testing, including some LPs for intrathecal chemotherapy, were not captured, potentially underestimating the total LPs during data collection period. Most importantly, the modeled avoided transfusions assume that transfusions given above a lower threshold would simply not have occurred, which is appropriate for utilization modeling but cannot capture all clinician-level reasons for transfusion. Additionally, some transfusions within the 24-hour pre-LP window may have been administered for routine prophylaxis or other indications unrelated to LP, potentially overestimating avoidable transfusions. Additionally, because post-LP bleeding complications were assessed using ICD-10 diagnosis codes without systematic review of spinal imaging, some complications may have been missed. In addition, our sample size is not sufficient to rule out very rare complications such as spinal hematoma, so the present study should be interpreted as a transfusion stewardship study rather than a definitive safety trial.

In conclusion, lowering the platelet transfusion threshold before LP has the potential to avoid platelet exposure in adult practice. Adoption of the new guideline-recommended threshold of <20 × 10^3^/μL would have produced the largest reduction in avoidable platelet use in our cohort, but even more conservative thresholds such as <30 × 10^3^/μL or <40 × 10^3^/μL would have yielded a meaningful reduction. Taken together, these findings suggest that the historic 50 × 10^3^/μL threshold is likely too high for routine adult LP practice and that revising institutional transfusion policies could avoid platelet transfusion events ^7,15^.

## Data Availability

All data produced in the present study are available upon reasonable request to the authors

## Acknowledgements

Yevgen Chornenkyy, MD, MSc, would like to express his sincere gratitude to Karina Chornenka Martin, MD; Spencer D. Martin, MD, PhD; Iryna Chornenka, MD; and Gena Chornenkyy for their continued encouragement and support.

The author thanks Mohammadreza (Sam) Pakyari, MD, PhD, for his recommendations regarding selected references.

The author thanks Rida A. Hasan, MD, for her assistance with the presentation of this project at the 2026 Association for the Advancement of Blood & Biotherapies (AABB) Annual Meeting.

The author also thanks Sandhya R. Panch, MD, MPH, Meghana Vivek, MD, Tammy Muller, PA-C, and Renee LeBlanc, RN, BSN, for their encouragement and support following the presentation of this work at Transfusion Medicine Rounds at the Fred Hutchinson Cancer Center in Seattle, Washington, USA.

The author thanks David A. Garcia, MD, and Kleber Yotsumoto Fertrin, MD, PhD, for their ongoing guidance, mentorship, and support during presentations of this work to the University of Washington Patient Blood Management Committee and the Transfusion Practice Committee.

Finally, the author extends his appreciation to his colleagues in the University of Washington Transfusion Medicine Laboratory/Division, including Tayler Reeves, MS, MLS(ASCP)cm; Crystal M. Berger, MLS(ASCP)cm; and Nina Sen, BB, SBB(ASCP)cm; and to his colleagues at Fred Hutchinson Cancer Center, including Leona A. Holmberg, MD, PhD; Masumi Ueda Oshima, MD, MA; Terry B. Gernsheimer, MD; Sioban B. Keel, MD; Carrie A. Graham, MSN, ARNP, AOCNP; Christine M. Yennaco, PA-C, MPH, MCHS; Gurpreet K. Tiwana, ARNP; Joanne L. Lang, MSN, ARNP; Meredith Durbin, ARNP; Catherine H. Patterson, PA-C; and Matthew H. Smith, MCHS, PA-C. The author is grateful for their ongoing clinical collaboration and shared commitment to advancing patient blood management and improving transfusion practices.

The author additionally thanks the many individuals whose contributions cannot all be acknowledged individually. Their thoughtful discussions, recommendations, and tireless day-to-day efforts to update transfusion guidelines, maintain transfusion standard operating procedures, and advance patient blood management education to the bedside collectively drive transfusion medicine practice forward.

## Funding

Not applicable

## Conflicts of Interest

The authors declare no conflicts of interest

## Type of study conducted

Retrospective cohort study

## Data Availability Statement

Data are available from the corresponding author on reasonable request, subject to institutional and regulatory restrictions.

## Abbreviation and Definition

AABB: Association for the Advancement of Blood & Biotherapies (formerly American Association of Blood Banks)
BMT: Bone marrow transplant
CCI: Corrected count increment
CSF: Cerebrospinal fluid
ED: Emergency department
EMR: Electronic medical record
FNHTR: Febrile non-hemolytic transfusion reaction
ICD-10: International Classification of Diseases, Tenth Revision
ICTMG: International Collaboration for Transfusion Medicine Guidelines
ICU: Intensive care unit
IQR: Interquartile range
IR: Interventional radiology
LP/LPs: Lumbar puncture(s)
OR: Operating room
PAS: Platelet additive solution
PATCH: Platelet Transfusion in Cerebral Haemorrhage trial
PLADO: Platelet Dose trial
PLT: Platelet
TACO: Transfusion-associated circulatory overload
UW: University of Washington

## Supplemental Methods: Identification of Post–Lumbar Puncture Spinal Hematoma

To evaluate possible post–lumbar puncture (LP) bleeding complications, we performed a supplementary electronic health record search for spinal hematoma and related neurologic diagnoses within 30 days after each LP episode. The 30-day surveillance window was selected to align with prior registry-based work evaluating spinal hematoma after LP, specifically the Danish nationwide cohort study by Bodilsen et al., which assessed 30-day spinal hematoma risk after LP and reported risks of 0.20% among patients without coagulopathy and 0.23% among patients with coagulopathy^1^. The diagnosis-code strategy was adapted from the supplemental diagnosis-code approach used in that study, particularly the code groupings listed in its supplemental tables, as documented in our project notes.

For each LP episode, the LP date was defined using the cerebrospinal fluid collection timestamp, which served as the procedural timestamp. Pre-LP platelet values and platelet transfusions were defined using a 24-hour pre-procedure window. The lowest platelet count collected within 24 hours before LP was used as the pre-LP platelet count for threshold classification. Platelet transfusions issued within 24 hours before LP were attributed to that LP episode. This 24-hour window was used for the final analysis, despite earlier data-extraction correspondence referencing a longer window.

To minimize missed post-LP spinal hematomas, we searched ICD-10 diagnosis codes assigned to both encounter diagnoses and hospital-account diagnoses within 30 days after LP, because these sources may not be identical. The ICD-10 codes searched were:

**G820** — flaccid paraplegia;

**G822** and **G822A** — paraplegia/paraplegia of lower extremities;

**G834** — cauda equina syndrome;

**G951A** — spinal hemorrhage;

**G952** — compression of spinal cord;

**G971** — postprocedural hematoma of nervous system;

**T885S** — complications following spinal puncture;

**T808C** — complications of infusion or transfusion;

**O295** and **O895** — obstetric spinal or epidural anesthesia complications.

These codes were selected to capture both direct spinal hematoma diagnoses and clinically adjacent neurologic complications that could represent miscoded or incompletely coded post-LP bleeding events.

## Supplementary Figure Legends

**Supplementary Figure 1.**
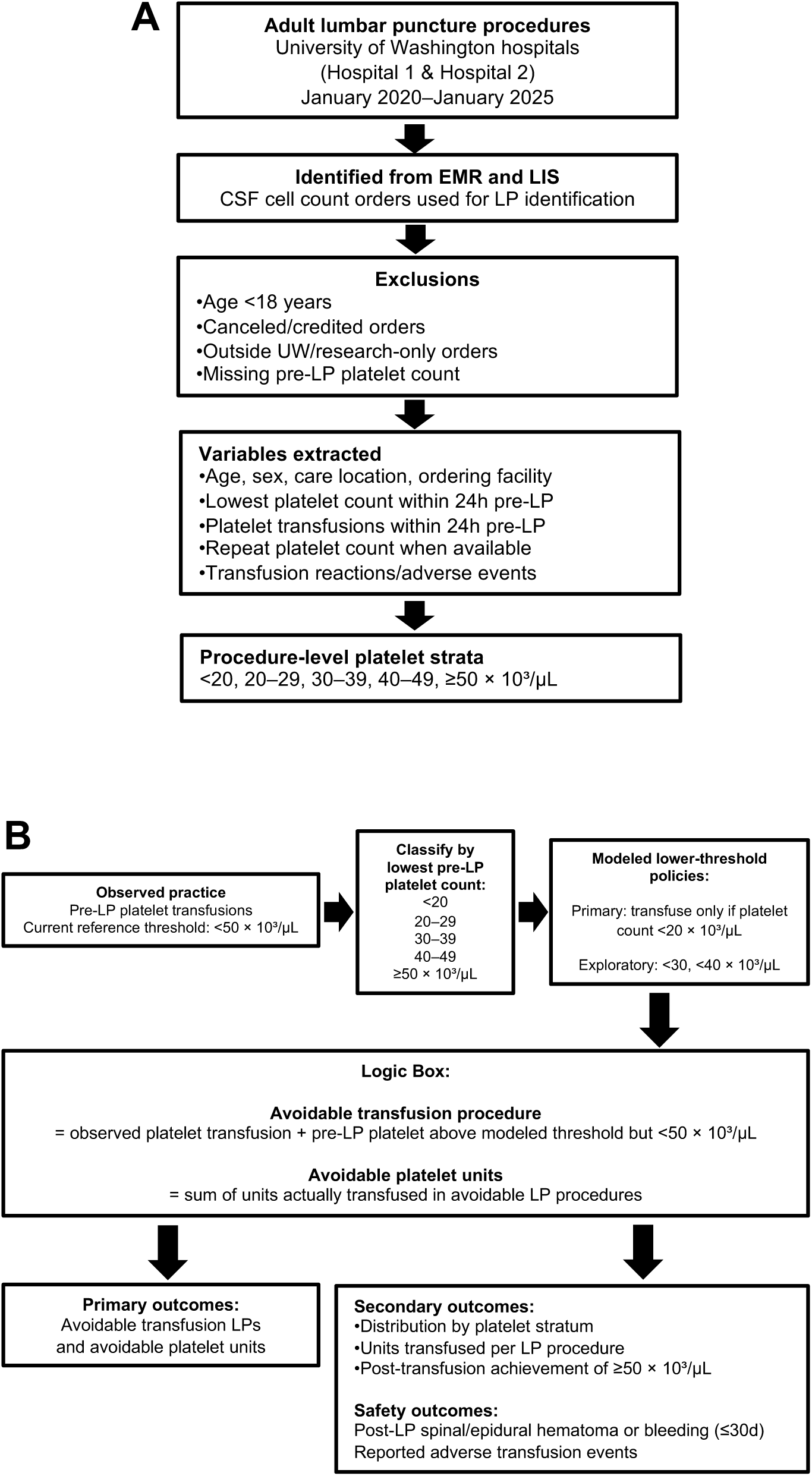
Study design, expected study analysis pipeline, for lumbar puncture (LP) procedures performed during study period. **A**. Cohort assembly flow diagram, summarizing the step wise study design including, study time period, identification of LP procedures using cerebrospinal fluid (CSF) count orders, exclusion criteria, extracted variables, and stratification by lowest platelet (PLT) count within 24 hours before LP (<20, 20–29, 30–39, 40–49, and ≥50 ×10³/μL). **B**. Flow diagram of the analytic framework comparing observed pre-LP PLT transfusion practice, based on the current reference threshold of <50 ×10³/μL, with modeled lower-threshold policies. With the primary modeled transfused threshold of PLT counts <20×10³/μL and additional thresholds of <30 and <40 ×10³/μL. Avoidable transfusion procedures were defined as observed transfusions occurring when the pre-LP PLT count exceeded the modeled threshold but remained <50 ×10³/μL; avoidable units were the PLT units transfused in those procedures. LP = lumbar puncture. EMR, electronic medical record; LIS, laboratory information system.

**Supplementary Figure 2.**
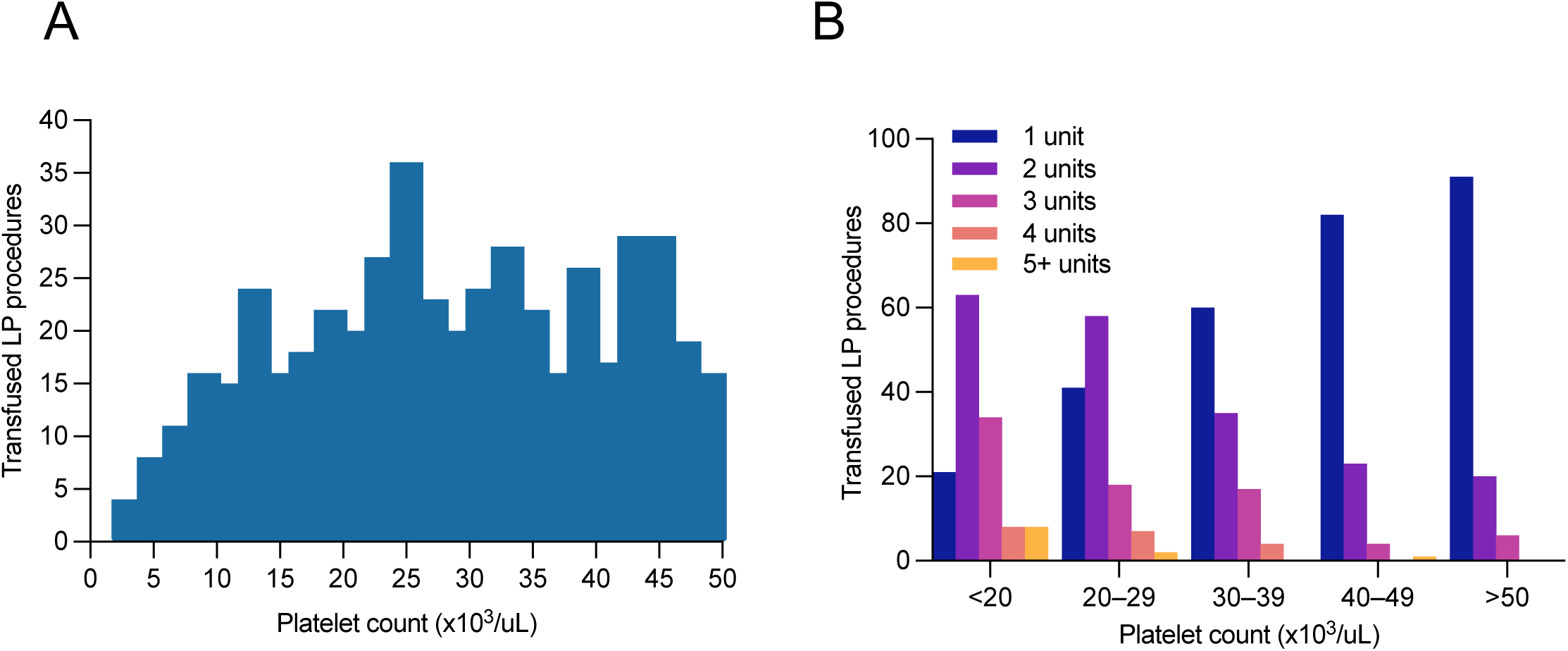
Platelet counts and platelet transfusion intensity by pre-LP platelet stratum. **A.** Histogram showing the distribution of pre-procedure platelet counts (×10^3^/μL) among lumbar puncture (LP) procedures that received platelet transfusion in the pre-LP window. **B.** Grouped bar plot showing the number of LP procedures receiving 1, 2, 3, 4, or ≥5 platelet units within each pre-LP platelet stratum. Only procedures receiving ≥1 platelet unit were included; procedures without platelet transfusion were excluded.

## Supplementary Tables

**Supplementary Table 1.** Transfused lumbar puncture (LP) procedures and total units when in the 40-44k to 45-50k subgroups.

| PLT stratum (×10<sup>3</sup>/µL) | Transfused LP procedures | % of 40-49 transfused LP procedures | Total PLT units | % of 40-49 PLT units | Units / transfused LP procedure |
|---|---|---|---|---|---|
| <44K (40–44) | 59 | 53.6 | 86 | 59.3 | 1.46 |
| ≥45K (45–49) | 51 | 46.4 | 59 | 40.7 | 1.16 |
| 40–49 | 110 | 100 | 145 | 100 | 1.32 |

**Supplementary Table 2.**
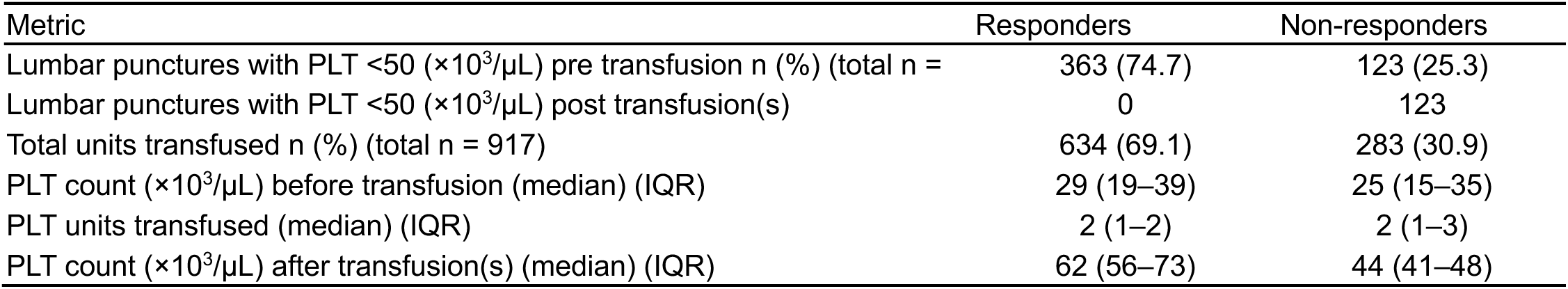
Responders vs non-responders to platelet (PLT) transfusions.

| Metric | Responders | Non-responders |
|---|---|---|
| Lumbar punctures with PLT <50 (×10<sup>3</sup>/µL) pre transfusion n (%) (total n = | 363 (74.7) | 123 (25.3) |
| Lumbar punctures with PLT <50 (×10<sup>3</sup>/µL) post transfusion(s) | 0 | 123 |
| Total units transfused n (%) (total n = 917) | 634 (69.1) | 283 (30.9) |
| PLT count (×10<sup>3</sup>/µL) before transfusion (median) (IQR) | 29 (19–39) | 25 (15–35) |
| PLT units transfused (median) (IQR) | 2 (1–2) | 2 (1–3) |
| PLT count (×10<sup>3</sup>/µL) after transfusion(s) (median) (IQR) | 62 (56–73) | 44 (41–48) |

**Supplementary Table 3.** Characterizing responders by platelet strata.

| Platelet strata (×10<sup>3</sup>/µL) | Lumbar puncture procedures | Total PLT units | Mean PLT units | Median PLT Units | % that increased >50 | Median increase in platelet count (bump) |
|---|---|---|---|---|---|---|
| <20 | 134 | 325 | 2.43 | 2 | 70.1 | 43.5 |
| 20-29 | 126 | 250 | 1.98 | 2 | 73 | 30 |
| 30-39 | 116 | 197 | 1.7 | 1 | 79.3 | 24 |
| 40-49 | 110 | 145 | 1.32 | 1 | 77.3 | 17.5 |

## Notes

### Competing Interest Statement

The authors have declared no competing interest.

### Author Declarations

Ethics committee/Institutional Review Board of University of Washington Medical Center gave ethical approval for this work (IRB# STUDY00024844).

